# AI-based analysis of perioperative voice changes and detection of postoperative vocal fold dysfunction following thyroid and parathyroid surgery: protocol for the RecurrSens prospective longitudinal observational study

**DOI:** 10.64898/2026.12.13.26370340

**Authors:** Maximilian Kießler, Jonas Fuchtmann, Lara Scala, Fray Yassine Lakhal, Maximilian Berlet, Anna Mikl, Luca Wegener, Dirk Wilhelm, Helmut Friess, Costanza Chiapponi

**Author notes:** <u>Corresponding author</u>.

## Abstract

**Introduction:** Postoperative vocal fold paralysis is a clinically relevant complication of thyroid and parathyroid surgery. Artificial intelligence (AI)-based voice analysis represents a promising approach for noninvasive detection. However, nonspecific surgery-related voice alterations pose a particular challenge in the perioperative setting, limiting the applicability of models developed using conventional voice disorder datasets. The RecurrSens study aims to establish a clinically characterized perioperative voice dataset to facilitate the development of AI-based diagnostic and prognostic tools tailored to this setting.

**Methods and analysis:** RecurrSens is a prospective longitudinal observational study with a planned multicenter expansion. Patients undergoing elective thyroid or parathyroid surgery complete standardized voice recording tasks using a dedicated web application before surgery and on postoperative days 1, 2, and 7. Voice recordings are linked to laryngoscopic findings, patient-reported outcomes, and detailed demographic, clinical, and perioperative data. Participants with postoperative vocal fold paralysis undergo additional weekly voice recordings for 3 months. The study aims to recruit a minimum of 100 participants with postoperative vocal fold paralysis, corresponding to an estimated total sample size of approximately 2,000–3,400 participants. The collected data will support the development and internal evaluation of AI-based models for the detection of postoperative vocal fold paralysis and the prediction of functional recovery.

**Ethics and dissemination:** The study was approved by the Ethics Committee of the Technical University of Munich (2026-194-S-KH). Study findings will be disseminated through national and international scientific conferences and peer-reviewed publications. Controlled scientific reuse of the dataset will be facilitated subject to participant consent and applicable data protection regulations.

**Trial registration:** German Clinical Trials Register (DRKS00042144).

**Strengths and limitations of this study:**

- The prospective study design enables the investigation of postoperative vocal fold paralysis against a background of nonspecific surgery-related voice alterations.
- Individual preoperative baseline recordings and longitudinal assessments support the development of both diagnostic and prognostic voice biomarkers.
- Standardized voice recordings are linked to detailed clinical and perioperative data and laryngoscopic reference findings.
- Variability in recording devices, acoustic environments, and laryngoscopic assessments may introduce additional sources of heterogeneity.
- The low incidence of postoperative vocal fold paralysis results in substantial class imbalance and necessitates recruitment of a large patient cohort.

## Introduction

### Background

Postoperative vocal fold paralysis is a clinically relevant complication of thyroid and parathyroid surgery, most commonly resulting from injury to the recurrent laryngeal nerve. Despite advances in surgical techniques and intraoperative neuromonitoring, postoperative vocal fold paralysis remains a significant concern, with reported incidence rates of approximately 3–6% and permanent vocal fold paralysis occurring in approximately 0.3–2% of patients. (1,2,3) The associated functional impairments, including dysphonia, vocal fatigue, dysphagia and respiratory symptoms, may considerably affect patients’ quality of life, occupational functioning and social participation.

Laryngoscopy remains the reference standard for assessing vocal fold mobility and identifying postoperative vocal fold paralysis (4,5). However, laryngoscopic assessment requires specialized equipment and trained personnel, limiting its scalability, particularly in the outpatient setting and during longitudinal follow-up. Furthermore, subjective voice changes alone are insufficient to reliably identify postoperative vocal fold paralysis, as voice alterations may also occur in patients with preserved vocal fold mobility.

A reliable, non-invasive and easily accessible method for identifying patients with a postoperative vocal fold paralysis could facilitate postoperative screening, support longitudinal monitoring of vocal fold recovery and potentially reduce the need for routine laryngoscopic examinations in selected patients.

### Voice as a digital biomarker

The human voice carries information about the functional and structural integrity of the larynx. Impaired vocal fold mobility alters glottal closure and vibration, resulting in characteristic changes in acoustic properties such as fundamental frequency, periodicity and spectral composition. Advances in digital signal processing and artificial intelligence (AI) have enabled the automated identification of such alterations, supporting the use of voice as a non-invasive digital biomarker for laryngeal disorders (6,7,8).

Several studies have demonstrated the feasibility of machine learning-based detection of unilateral vocal fold paralysis (UVFP) from voice recordings (6,7,8,9). Deep learning approaches have also shown the potential to differentiate UVFP from other laryngeal pathologies and to assess the degree of vocal fold compensation (8,9,10). However, the generalizability of these approaches remains a major challenge. Recording conditions, vocal intensity and dataset-specific characteristics may introduce systematic biases, limiting the transferability of models to different clinical settings (6,9).

The perioperative setting presents a particular challenge for AI-based voice analysis. Thyroid and parathyroid surgery may induce substantial changes in voice characteristics even in patients with preserved vocal fold mobility. Factors such as endotracheal intubation, laryngeal oedema, surgical manipulation of cervical soft tissues and alterations in extralaryngeal muscle function may contribute to postoperative voice changes independently of recurrent laryngeal nerve injury (11,12). Patient-reported voice changes may persist for up to 12 months after thyroidectomy, even in the absence of vocal fold paralysis (13). Consequently, the diagnostic task in the perioperative setting extends beyond distinguishing healthy from pathological voices. Instead, AI models must differentiate non-specific surgery-related voice alterations from those attributable to vocal fold paralysis. Models developed using conventional voice disorder datasets may therefore have limited applicability in the postoperative setting.

To our knowledge, no sufficiently large and clinically characterized perioperative voice dataset with laryngoscopically confirmed vocal fold mobility status is currently available to support the development and robust evaluation of AI models specifically designed to distinguish postoperative vocal fold paralysis from non-specific surgery-related voice alterations. This represents a critical gap in the development of AI-based diagnostic tools for postoperative screening.

### Rationale for the RecurrSens study

The RecurrSens study was designed to address the lack of clinically characterized perioperative voice data by establishing a prospective longitudinal dataset of patients undergoing thyroid and parathyroid surgery. Standardized voice recordings are collected before and at predefined time points after surgery and linked to laryngoscopic findings, clinical characteristics, perioperative parameters and patient-reported voice impairment.

The availability of individual preoperative voice recordings represents a key methodological aspect of the study. Rather than relying exclusively on the acoustic characteristics of postoperative voice recordings, this approach enables the analysis of intraindividual voice changes relative to a preoperative baseline. Accounting for interindividual variability in voice characteristics may facilitate the identification of acoustic changes specifically associated with postoperative vocal fold paralysis. Furthermore, the inclusion of patients with and without postoperative vocal fold paralysis allows the development of models within the intended clinical target population.

In addition to the diagnostic application, the longitudinal collection of voice recordings in patients with postoperative vocal fold paralysis provides an opportunity to investigate acoustic changes associated with functional recovery. This may facilitate the identification of early prognostic voice biomarkers and ultimately support the development of AI-based tools for predicting and monitoring vocal fold recovery.

By integrating standardized voice recordings with clinical and laryngoscopic reference data, the RecurrSens study aims to establish a methodological foundation for the development of AI-based diagnostic and prognostic tools tailored to the perioperative setting. Additionally, the study will provide further insights into voice changes following cervical endocrine surgery beyond those attributable to recurrent laryngeal nerve injury, including changes potentially associated with impairment of the external branch of the superior laryngeal nerve.

### Study aims and endpoints

The primary aim of this prospective longitudinal observational study is to establish a clinically characterized perioperative voice dataset comprising standardized voice recordings linked to laryngoscopic findings, patient-reported outcomes, and relevant clinical and perioperative data.

This dataset will provide the foundation for the development and internal evaluation of AI-based models for the detection of postoperative vocal fold paralysis and the prediction of functional recovery. Furthermore, the study aims to explore the potential clinical utility of AI-based voice analysis as a noninvasive postoperative screening tool. An overview of the study objectives, analytical endpoints, and model performance measures is provided in Table 1.

**Table 1.** Overview of study objectives, analytical endpoints, and model performance measures.

| **Category** | **Description** |
|---|---|
| **Primary objective** | Establishment of a clinically characterized perioperative voice dataset |
| **Diagnostic endpoint** | Postoperative vocal fold paralysis confirmed by laryngoscopy on postoperative day 2 |
| **Prognostic endpoint** | Laryngoscopically confirmed recovery of vocal fold mobility during clinical follow-up |
| **Patient-reported outcome** | Perioperative and longitudinal changes in VHI-10 scores |
| **Exploratory analyses** | Demographic, clinical, and perioperative factors associated with voice changes |
| **Model performance measures** | Sensitivity, specificity, AUROC, PPV, NPV, and F1 score |

VHI-10, Voice Handicap Index-10; AUROC, area under the receiver operating characteristic curve; PPV, positive predictive value; NPV, negative predictive value.

## Methods and analysis

### Study design and setting

RecurrSens is a prospective longitudinal observational study initiated at the Department of Surgery, TUM University Hospital, Munich, Germany, with a planned expansion to a multicenter study. The study involves the collection of standardized perioperative voice recordings and associated clinical data from patients undergoing elective thyroid and parathyroid surgery. All diagnostic and therapeutic procedures are performed according to routine clinical practice and remain unaffected by study participation. Voice recordings and patient-reported outcomes are collected in the clinical setting and remotely following hospital discharge. The planned multicenter expansion aims to increase the number of patients with postoperative vocal fold paralysis and improve the generalizability of the dataset across different clinical settings.

This manuscript describes version 1.1 of the RecurrSens study protocol, dated April 28, 2026. Recruitment commenced in May 2026 and is expected to continue until December 2029, with scheduled follow-up assessments expected to be completed by March 2030.

The preparation of this manuscript was guided by the applicable recommendations of the Standardized Protocol Items Recommendations for Observational Studies (SPIROS 2026) checklist (14). The completed SPIROS checklist is provided as supplemental material.

### Patient and public involvement

Patients were not directly involved in the formulation of the research questions or the initial study design. However, patient feedback was incorporated into the development of the RecurrSens web application. We will continue to actively seek feedback from study participants throughout their involvement in the study to inform both the further development of the web application and the design, acceptability and practical implementation of future AI-based voice screening tools in clinical practice.

### Study population and eligibility criteria

The study aims to recruit and longitudinally assess patients undergoing elective thyroid or parathyroid surgery, irrespective of the underlying indication for surgery.

#### Inclusion criteria

- Scheduled elective thyroid or parathyroid surgery.
- Sufficient cognitive ability to complete the study-specific voice recording tasks.

#### Exclusion criteria

- Age below 18 years.
- Lack of capacity to provide informed consent.
- Emergency surgery.

### Participant recruitment

Patients scheduled for elective thyroid or parathyroid surgery are identified and approached by the study team during their preoperative consultation. Eligible patients receive written and verbal information about the study, including the study procedures, follow-up schedule, and data management. Written informed consent is obtained prior to any study-specific assessments. Recruitment is initially conducted at TUM University Hospital and will be extended to additional participating centers as part of the planned multicenter expansion.

To ensure standardized study procedures and consistent data collection across participating centers, study personnel at additional centers will receive structured training prior to the initiation of recruitment. The training plan for study personnel is provided as supplemental material.

### Participant withdrawal and loss to follow-up

Participants may withdraw their consent at any time without providing a reason or affecting their medical care. Upon withdrawal of consent, previously collected research data will be deleted or anonymized unless statutory retention requirements apply.

Participant withdrawals and loss to follow-up will be documented, including the reasons where available. Incomplete follow-up alone will not result in exclusion from the study. Available data may be included in analyses where appropriate, provided that consent remains valid.

Participants who withdraw or are lost to follow-up will not be individually replaced. Recruitment will continue in accordance with the study’s recruitment targets.

### Study procedures

#### Study schedule

Participants undergo standardized voice recordings, assessment of patient-reported voice impairment using the Voice Handicap Index-10 (VHI-10), and laryngoscopic assessment of vocal fold mobility before surgery (15). Voice recordings are repeated on postoperative days (PODs) 1 and 2, with additional VHI-10 and laryngoscopic assessments on POD 2.

Subsequent follow-up depends on the postoperative laryngoscopic findings. Participants with preserved vocal fold mobility complete a final voice recording and VHI-10 assessment on POD 7. Participants diagnosed with postoperative vocal fold paralysis complete weekly voice recordings for 3 months, with additional VHI-10 assessments on PODs 30 and 90. Voice recordings following hospital discharge are obtained remotely using the RecurrSens web application. An overview of the study schedule is provided in figure 1.

**Figure 1.**
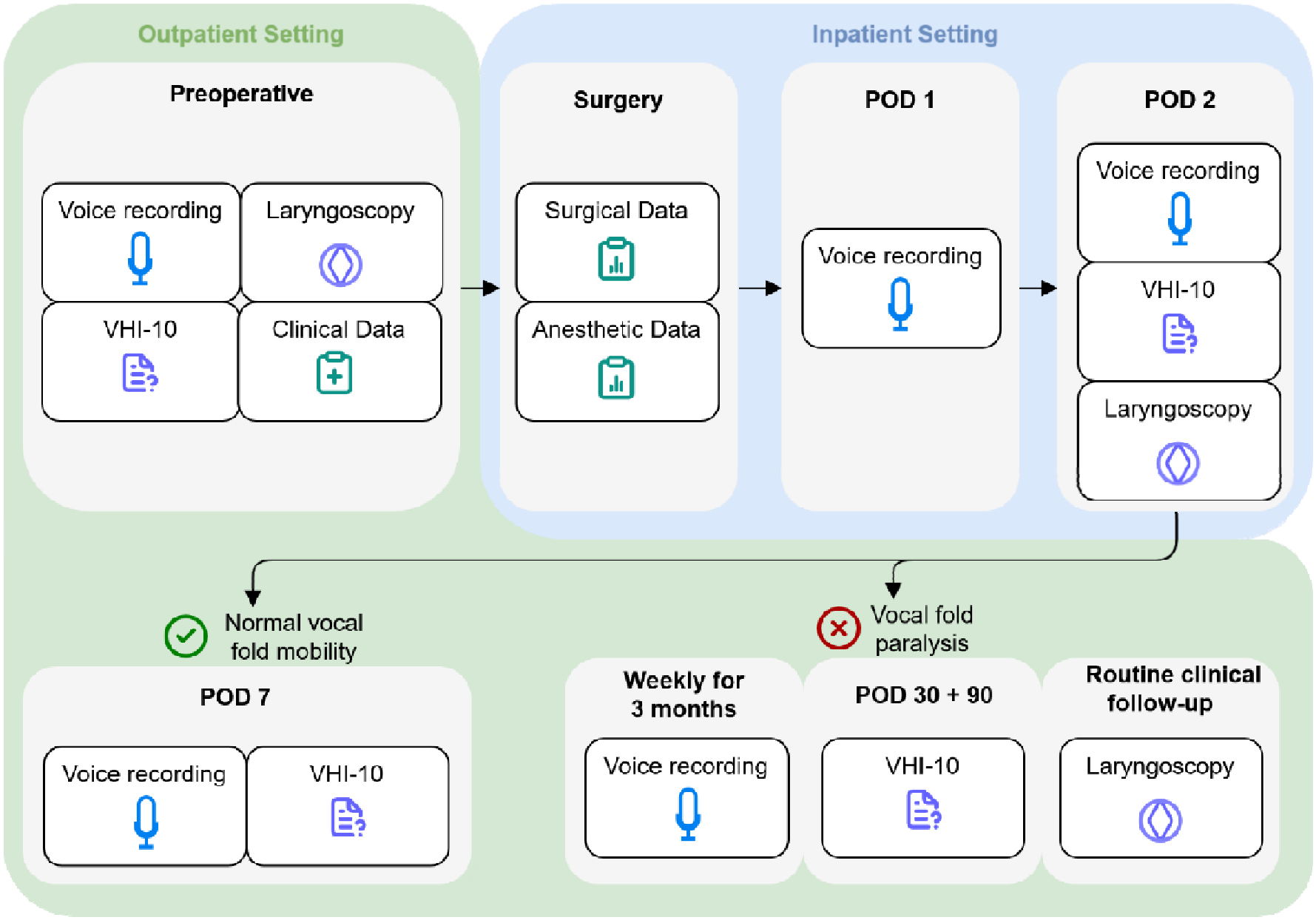
Overview of the RecurrSens study workflow. Standardized voice recordings, patient-reported outcomes, laryngoscopic findings, and clinical and perioperative data are collected in outpatient and inpatient settings. The follow-up schedule is determined by the laryngoscopic findings on postoperative day 2. Participants with normal vocal fold mobility complete a final assessment on postoperative day 7, whereas participants with vocal fold paralysis undergo longitudinal follow-up for 3 months. Additional laryngoscopic findings are collected from routine clinical follow-up. POD, postoperative day; VHI-10, Voice Handicap Index-10.

#### RecurrSens web application

A dedicated web application (RecurrSens) was developed to facilitate standardized voice data collection in both clinical and home settings. The application is accessible through a web browser on participants’ smartphones without requiring additional software installation. Participants are guided through a predefined sequence of voice recording tasks with standardized instructions. Each recording can be played back and repeated before submission. The application enables participants to independently complete voice recordings following hospital discharge, facilitating longitudinal data collection without requiring additional hospital visits.

The web-based approach was chosen to minimize barriers to participation, facilitate integration into routine clinical workflows, and support the planned multicenter expansion of the study.

A demonstration version of the RecurrSens web application is publicly available at https://demo.recurrsens.eu/demo and is regularly updated to reflect the current stage of model development.

#### Voice recording tasks

The voice recording protocol comprises a standardized set of 15 tasks designed to capture different aspects of vocal function, including sustained phonation, pitch modulation, vowel transitions, connected speech, and singing (see Table 2). Participants are instructed to sustain each of the three vowels /a/, /u/, and /i/ at a low, habitual, and high pitch, as well as with varying pitch. An additional task involves a continuous transition between the vowels /i/, /a/, and /u/.

**Table 2.** Standardized voice recording tasks.

| **Voice task** | **Pitch modulation** | **Recordings** | **Minimum duration** |
|---|---|---|---|
| **Sustained /a/** | Low, habitual, high, varying | 4 | 2 s |
| **Sustained /u/** | Low, habitual, high, varying | 4 | 2 s |
| **Sustained /i/** | Low, habitual, high, varying | 4 | 2 s |
| **Vowel transition /i/–/a/–/u/** | — | 1 | — |
| **Standardized sentence** | — | 1 | — |
| **Singing** | — | 1 | — |
| **Total** |  | **15** |  |

To capture vocal characteristics beyond sustained phonation, participants are asked to repeat a standardized German sentence (“Guten Tag, wie geht es Ihnen?” [Good day, how are you?]) and to sing “*Happy Birthday*.” All tasks are presented in a predefined sequence with standardized instructions provided through the RecurrSens web application.

#### Recording environment and quality assurance

Voice recordings are obtained in both clinical and home settings using participants’ own mobile devices. Participants receive standardized instructions to perform the recording tasks in a quiet room to minimize background noise. Browser-based automatic gain control, noise suppression, and echo cancellation are disabled where technically supported to minimize alterations of the original acoustic signal.

Recording quality is automatically assessed within the web application. Audio signals are segmented into 30-ms frames, and background noise is estimated from the quietest 5% of frames. Signal levels are assessed within voice-active frames rather than across the entire recording to account for natural pauses. Recordings must contain at least 0.3 seconds of voice activity and have a mean voice-active signal level of at least −45 decibels relative to full scale (dBFS). Recordings are rejected if more than 0.1% of audio samples reach full scale or if the signal-to-noise ratio is below 15 dB. The latter criterion is applied only when background noise can be reliably estimated.

A minimum recording duration of 2 seconds is required for all voice tasks except the vowel transition task (/i/–/a/–/u/), the standardized spoken sentence, and the singing task. Participants receive automated feedback if recording quality is insufficient and can listen to and repeat recordings before submission.

Information on the recording device is collected to enable subsequent assessment of hardware-related variability. Although recordings under real-world conditions introduce variability in audio quality, this approach reflects the intended clinical application of the future AI-based screening tool and allows its robustness across different recording environments and devices to be investigated.

#### Laryngoscopic assessment

Laryngoscopic assessment of vocal fold mobility is performed preoperatively and on postoperative day 2 as part of routine clinical care. Examinations are conducted by qualified otolaryngologists from an independent department who do not have access to the collected voice data or AI-generated predictions. Laryngoscopic findings serve as the clinical reference standard for model development and evaluation.

Vocal fold mobility is classified as normal mobility, reduced mobility (paresis), or complete immobility (paralysis). Patients with preexisting vocal fold dysfunction are included in the study but will be analyzed separately from patients with newly developed postoperative vocal fold dysfunction. Their data may support the future development of AI-based tools for preoperative screening.

In patients with postoperative vocal fold dysfunction, subsequent laryngoscopic examinations are performed as part of routine clinical follow-up at intervals determined by the treating physicians. The timing and findings of these examinations are documented to assess functional recovery. No fixed intervals for follow-up laryngoscopy are specified by the study protocol, and no additional laryngoscopic examinations are performed specifically for the study.

#### Clinical annotation

Detailed clinical phenotyping is performed alongside voice data collection to provide a clinical reference for the development and evaluation of AI-based models. Preoperative and postoperative laryngoscopic findings serve as the reference standard for vocal fold mobility. Patient-reported voice impairment is assessed using the Voice Handicap Index-10 (VHI-10). Additional demographic, clinical, surgical, and anesthesiologic data are collected to characterize the study population and account for potential confounding factors affecting perioperative voice characteristics. In patients with postoperative vocal fold paralysis, findings from follow-up laryngoscopic examinations and information on therapeutic interventions are collected to support the analysis of functional recovery. An overview of the collected data is provided in Table 3.

**Table 3.** Clinical annotations and voice recordings collected as part of the RecurrSens study.

| **Category** | **Participants** | **Data** |
|---|---|---|
| **Demographics** | All | Age, sex, body mass index, first language, dialect |
| **Medical history** | All | Thyroid or parathyroid disease, preexisting laryngeal disorders, relevant comorbidities, medication, previous cervical surgery and irradiation |
| **Lifestyle and occupational factors** | All | Smoking, alcohol consumption, occupational voice demands |
| **Surgical characteristics** | All | Type and extent of surgery, operative time, histopathological findings |
| **Intraoperative neuromonitoring** | All | Monitoring modality, signal amplitude, latency, electrophysiological recordings |
| **Anesthesiologic characteristics** | All | Endotracheal tube size, Mallampati classification, difficult airway, video laryngoscopy |
| **Voice recording tasks** | All | Sustained vowels at different pitches, vowel transitions, standardized spoken sentence, singing |
| **Recording characteristics** | All | Recording device |
| **Patient-reported outcome measures** | All | Voice Handicap Index-10 (VHI-10) |
| **Laryngoscopic assessment** | All | Preoperative and postoperative vocal fold mobility |
| **Nerve injury characteristics** | Patients with postoperative vocal fold paralysis | Suspected mechanism of injury, injury classification, surgeon's assessment of recovery prognosis |
| **Longitudinal follow-up** | Patients with postoperative vocal fold paralysis | Weekly voice recordings, VHI-10, follow-up laryngoscopic findings, speech therapy |

#### Data management

Voice recordings collected through the RecurrSens web application are temporarily stored on a server compliant with the General Data Protection Regulation (GDPR) and transferred within 3 days to a secured, offline research computer at TUM University Hospital. Access to study data is restricted to authorized members of the study team.

Clinical data are pseudonymized using unique participant identifiers, allowing linkage of longitudinal voice recordings with corresponding clinical annotations. Personally identifiable information and the participant identification key are stored separately from the research dataset.

Given the potentially identifiable nature of voice recordings, acoustic features will be extracted from the original recordings for downstream model development to mitigate privacy risks. Any future sharing of pseudonymized study data with third parties will be restricted to scientific purposes and subject to explicit participant consent.

#### Quality assurance and control

Audio recordings undergo automated quality checks as described above. Clinical data will be manually reviewed by the study team for completeness, plausibility, and consistency. Given the observational nature and minimal additional risk of the study, independent external monitoring and source data verification are not planned.

### Data Analysis

The clinically characterized perioperative voice dataset will provide the foundation for the development and evaluation of AI-based approaches for the detection of postoperative vocal fold paralysis and the prediction of functional recovery. Analyses will focus on postoperative voice characteristics, intraindividual voice changes relative to the preoperative baseline, and longitudinal changes associated with vocal fold recovery. The contribution of demographic, clinical, and perioperative variables to diagnostic and prognostic model performance will also be explored.

Given the exploratory nature of the study and the rapidly evolving field of AI-based voice analysis, the analytical framework is intentionally designed to accommodate a range of signal processing and machine learning approaches, including emerging methodologies. Furthermore, the dataset will enable exploratory analyses of factors influencing perioperative voice changes and the potential clinical utility of AI-based postoperative screening.

#### Acoustic feature extraction and representation

Voice recordings will be processed using established and emerging audio signal processing techniques to derive representations of vocal characteristics relevant to vocal fold function. These may include conventional acoustic features, such as fundamental frequency, jitter, shimmer, and harmonics-to-noise ratio, as well as time-frequency representations, including spectrograms and mel-frequency cepstral coefficients (MFCCs). Learned representations derived from pretrained speech and audio models will also be considered.

Different approaches to feature extraction and representation will be explored individually and in combination. Features may be derived from individual voice recordings, intraindividual differences between preoperative and postoperative recordings, and longitudinal changes during follow-up. The selection of appropriate representations will be guided by their diagnostic and prognostic relevance, robustness, and suitability for the intended clinical application.

#### Model development

Various machine learning approaches, including conventional machine learning algorithms, deep learning architectures, and pretrained models, will be explored for diagnostic and prognostic purposes. Diagnostic models will be developed using postoperative voice recordings alone or in combination with preoperative recordings to investigate the added value of intraindividual voice changes. Prognostic models will investigate the relationship between longitudinal voice characteristics and functional vocal fold recovery.

Both voice-based and multimodal approaches incorporating demographic, clinical, and perioperative variables will be considered. Model selection and optimization will be guided by predictive performance, robustness, interpretability, and suitability for the intended clinical application.

#### Statistical analysis

Descriptive statistics will be used to characterize the study population, clinical findings, and voice data. Perioperative and longitudinal changes in voice characteristics and patient-reported outcomes will be analyzed in relation to laryngoscopic findings, accounting for repeated measurements and potential confounding factors. Statistical methods will be selected according to the research question and data structure, with appropriate consideration of missing data and incomplete follow-up.

#### Model evaluation and validation

Model performance will be evaluated using appropriate diagnostic and prognostic performance metrics, including sensitivity, specificity, positive and negative predictive values, area under the receiver operating characteristic curve (AUROC), and F1 score. Performance estimates will be reported with corresponding confidence intervals.

Data partitioning and cross-validation will be performed at the participant level to prevent data leakage between training, validation, and test datasets. Model robustness will be assessed across relevant demographic, clinical, and recording-related subgroups where sample sizes permit.

Prospective clinical validation of the developed AI-based screening tool against laryngoscopic assessment is beyond the scope of the present study and is planned as a subsequent independent project.

#### Sample size considerations

Given the exploratory nature of the study, no formal hypothesis-based sample size calculation was performed. Sample size requirements for diagnostic prediction models depend on the number of outcome events, model complexity, and the predictive strength of available features, which cannot be reliably determined in advance (16).

Previous studies investigating AI-based detection of vocal fold paralysis included 77 and 97 patients with vocal fold paralysis, respectively (6,8). Accordingly, RecurrSens aims to recruit at least 100 participants with postoperative vocal fold paralysis. Assuming an incidence of 3–5%, this corresponds to approximately 2,000–3,400 participants.

The study deliberately incorporates real-world variability in recording devices, acoustic environments, and clinical settings. Although this heterogeneity may increase sample size requirements, it is intended to improve model robustness and generalizability.

The recruitment target represents a pragmatic minimum rather than a definitive sample size. Following adaptive sample size approaches, learning curves will be used to assess model performance and inform subsequent recruitment targets (17,18). Sequential evaluations will consider discrimination, calibration, and individual-level prediction stability. Modeling strategies, evaluation intervals, and quantitative stopping criteria will be specified in a statistical analysis plan before sequential analyses begin. These analyses will be restricted to the development dataset to preserve the independence of the final model evaluation.

#### Strengths and limitations

The major strength of the RecurrSens study is its prospective design tailored to the intended clinical target population, enabling the investigation of voice alterations associated with postoperative vocal fold paralysis against a background of nonspecific surgery-related voice changes. Individual preoperative baseline recordings allow for the analysis of intraindividual voice changes, while the combination of standardized voice recording tasks, detailed clinical phenotyping, and laryngoscopic reference findings provide a comprehensive foundation for model development. Longitudinal assessments enable the investigation of both diagnostic and prognostic voice biomarkers. Furthermore, the deliberate incorporation of real-world variability in recording devices and acoustic environments, together with a scalable web-based data collection approach and the planned multicenter expansion, is intended to facilitate the development of clinically applicable and generalizable AI-based tools.

Several limitations should be acknowledged. The relatively low incidence of postoperative vocal fold paralysis necessitates recruitment of a large patient cohort and results in substantial class imbalance, posing challenges for model development and evaluation. Variability in recording devices and acoustic environments may affect audio quality and introduce additional sources of heterogeneity. Furthermore, interobserver variability in laryngoscopic assessments, particularly across participating centers, may affect the consistency of the clinical reference standard. The absence of standardized intervals for follow-up laryngoscopy may limit the temporal precision with which vocal fold recovery can be assessed. Generalizability of the findings to other linguistic populations may be limited due to the predominance of German-language voice recordings. Remote data collection may result in incomplete follow-up assessments, particularly in patients requiring prolonged monitoring. Finally, although the study provides a foundation for model development and internal evaluation, prospective clinical validation of the developed AI-based screening tool will require a subsequent independent study.

## Data Availability

Data available on request.

## Ethics and dissemination

The RecurrSens study was reviewed and approved by the Ethics Committee of the Technical University of Munich on June 26, 2026 (reference number: 2026-194-S-KH) and is registered in the German Clinical Trials Register (DRKS00042144). Additional ethical and institutional approvals will be obtained as required for the planned multicenter expansion.

All participants provide written informed consent prior to any study-specific procedures. Participation is voluntary and does not interfere with routine clinical care. Participants receive no financial compensation for study participation. The participant information sheet and informed consent form are provided as supplemental material.

The study involves minimal additional risk, as study-specific procedures are limited to noninvasive voice recordings and questionnaires. Given the potentially identifiable nature of voice recordings, participants are specifically informed about the collection, storage, processing, and intended scientific use of their voice data. Any future sharing of pseudonymized research data with third parties will be subject to explicit participant consent and applicable data protection regulations.

Study findings will be disseminated through national and international scientific conferences and peer-reviewed publications. To make the findings accessible to study participants and the general public, lay summaries will also be disseminated through the hospital’s social media channels.

## Declarations

### Contributors

MK and JF conceptualized and designed the study and supervised the technical development. LS collected patient feedback to inform the development of the web application and refinement of the study protocol. FYL established the technical foundation for the audio processing workflow and the web application. AM, MB and LW provided methodological feedback throughout the study development process. DW, HF and CC provided overall scientific supervision and guidance. PH contributed with his phoniatric expertise in designing the voice tasks.

MK drafted the manuscript. All authors critically revised the manuscript and approved the final version. MK is the guarantor of the study.

### Declaration of AI use

ChatGPT (OpenAI; GPT-5.6 and GPT-6.2) was used to assist with manuscript drafting and language editing. The authors reviewed and revised the AI-assisted content and take full responsibility for the accuracy and integrity of the final manuscript.

### Patient consent for publication

Not applicable.

